# Ability of the SAFE Loop to Proactively Investigate Medication Safety Issues on Hospital Nursing Units: Intervention Arm of a Cluster Randomized Clinical Trial

**DOI:** 10.64898/2026.12.28.26371614

**Authors:** Teryl K. Nuckols, Donna Leang, Nabeel Ǫureshi, Bernice L. Coleman, Pamela Roberts, Edward G. Seferian, Tara N. Cohen, Jennifer Astasio, Maranatha Ayodele, Rebecca Burr, Romina Kim, Eileen Lu, Robert Matthews, Jennifer G. Poole, Shabnam Pourhassani, Aryabod Razipour, Zhenzhen Xu, Brandon T. Truong, Falisha Kanji, Johan Carrascoza-Bolanos, Andrew J. Henreid, Carl T. Berdahl

## Abstract

**Background:** Few strategies for improving patient safety proactively engage frontline clinicians and report back to them about changes made. Medication events are a leading safety problem. This analysis assessed the ability of the Safety Action Feedback and Engagement (SAFE) Loop to proactively investigate and mitigate medication safety issues.

**Methods:** As part of a cluster randomized trial, the SAFE Loop was implemented on 10 inpatient nursing units at an academic medical center in Los Angeles in 2022 to 2025. On each unit, the SAFE Loop involved inviting nurses to suggest medication safety issues, asking unit leaders to prioritize one Target Event, training nurses in reporting; conducting abbreviated root-cause analyses (RCAs), working with unit leaders who selected mitigation strategies, and reporting findings and plans back to frontline nurses. Outcomes included medication safety issues suggested by nurses, Target Events prioritized by unit leaders, Target Event incident reports submitted in the six months preceding implementation, work-system factors identified by RCAs, and mitigation strategies selected by unit leaders.

**Results:** Nurses suggested 32 issues, with commonalities across units. For 10 Target Events, 14 total incident reports were submitted before implementation. RCAs detected 175 work-system factors, in organizational (43 factors, 25%), tools/technology (44, 25%), task (38, 22%), people (33, 19%), and environmental (17, 9.7%) categories. Unit leaders selected 24 mitigation strategies, which exhibited high acceptability; favorable feasibility, cost/benefit, and sustainability; and moderate anticipated effectiveness. Hospital leaders, pharmacy leaders, nursing unit leaders, physicians, frontline nurses, and external entities shared responsibility for taking action.

**Conclusions:** The SAFE Loop proactively identified medication safety issues that were rarely detected via traditional incident reporting, revealed in-depth actionable insights into contributing factors, and produced feasible system-level mitigation strategies.

**Key Messages:** *• What is already known on this topic:* Can a novel intervention, the Safety Action Feedback and Engagement (SAFE) Loop, proactively investigate and mitigate medication safety issues on nursing units?

*• What this study adds:* The SAFE Loop proactively identified medication safety issues on nursing units that were rarely detected via traditional incident reporting, revealed in-depth actionable insights into contributing factors, and produced feasible system-level mitigation strategies.

*• How this study might affect research, practice or policy:* Hospitals could add the SAFE Loop as a novel proactive strategy for improving safety through the engagement of frontline clinicians.

## INTRODUCTION

Over the past thirty years, hospitals have developed sophisticated, multifaceted systems to promote medication safety.^1–4^ Many components are implemented by nurses due to the critical roles that they play in not only administering medications and monitoring for adverse effects, but also averting ordering and dispensing errors.^2, 5^ Technological solutions used by nurses include automated dispensing cabinets, bar coding systems, and “smart” intravenous infusion pumps,^2, 6–8^ whereas task-related strategies include checklists (e.g., “5 rights” of medication administration), hands-on in-service trainings, and specialized protocols for high-risk medications, among others.^2–5^

Despite these advanced systems, adverse drug events remain the leading patient safety problem in hospitals,^9^ and assuring medication safety is a complex challenge. Patient age, comorbidity, and acuity continue to rise;^10^ rates of polypharmacy are climbing;^11^ and pressures to optimize hospital throughput and efficiency are greater than ever.^4, 12^ Moreover, strategies and interventions designed to improve medication safety are themselves sources of complexity and risk in the nursing environment.^3, 4, 7, 8^ Due to these factors, hospitals have a pressing need to proactively detect and mitigate medication safety issues that are emerging, unrecognized, or unresolved.^3^

In response, our team developed the novel Safety Action Feedback and Engagement (SAFE) Loop to proactively investigate and mitigate medication safety issues in hospitals. This intervention leverages clinicians’ unique first-hand knowledge of patient safety risks and challenges in the local care environment, integrates multiple information sources to gain rich insights into contributing work-system factors,^13^ and uses these insights to design and implement feasible system-level solutions.^14^ In a pragmatic trial, we randomized 20 hospital nursing units to the SAFE Loop versus usual care. The present work sought to describe the results of the ten SAFE Loop investigations in the intervention arm, via a post-hoc secondary analysis.

## METHODS

This analysis is reported in accordance with the STROBE Statement and SQUIRE 2.0 guidelines.^15, 16^ Prior publications describe intervention development and trial design (clinicaltrials.gov registration NCT05381441).^17–20^ A concurrent paper describes the effects of the SAFE Loop on incident reporting practices, a primary trial outcome.^21^

### Setting and Participants

This study was conducted at a large academic medical center in Los Angeles, California. Acute care nursing units were eligible for the trial, including medical and surgical floor units, intensive care units, obstetric/postpartum, and pediatric units. The trial excluded one nursing unit involved in intervention development as well as ambulatory clinics, operating/procedure rooms, post-anesthesia care units, and diagnostic and therapeutic services. The present analysis focused on acute care nursing units randomized to the intervention arm. Hospital nursing units exclusively employed registered nurses.

### Context / Baseline / Usual Care

An organization-wide patient safety program employs a systematic, coordinated, and continuous approach to reduce medical errors and hazardous conditions. Specific activities include root-cause analyses, leader walk rounds, failure mode and effects analysis, monitoring of safety culture, a “safety star” recognition program, and other initiatives. Relevant hospital-wide quality initiatives include the Hospital Nursing Shared Leadership Council and MD-RN Collaboratives.

To support medication safety, a senior pharmacist and an interdisciplinary committee oversee a multifaceted program. Dedicated initiatives focus on medication reconciliation, pain management and opioid prescribing, antibiotic stewardship, and high-risk medications, among others. Electronic tools include bar code medication administration systems (part of the EHR), infusion pumps designed to intercept dosing errors (BD Alaris™ Infusion System; Becton, Dickinson and Company; Franklin Lakes, NJ), and automated dispensing cabinets located on each nursing unit (BD Pyxis^TM^; Becton, Dickinson and Company; Franklin Lakes, NJ). A fully electronic health record system (Epic Systems, Verona, Wisconsin) is integrated with these tools.

For incident reporting and analysis, the hospital uses the RLDatix platform (Datix Limited, London, United Kingdom). Data entry interfaces include structured fields and unlimited space for a free-text narrative description. Nurses are oriented to the platform during onboarding. Typically, over 5,000 medication-related reports are submitted per year, the majority by nurses. After submission, all medication-related reports are reviewed by local nursing unit leaders and the interdisciplinary medication safety committee, with in-depth follow-up investigations of incidents the committee deems to be higher priority and assignment of revised harm ratings.^22^

### Safety Action Feedback and Engagement (SAFE) Loop Intervention

The SAFE Loop includes six steps total across three major phases (**Figure 1**).^17, 18^ Implementation occurred on individual nursing units over two waves (the second divided into two wavelets) from June 3, 2022 to June 16, 2025.

**Figure 1:**
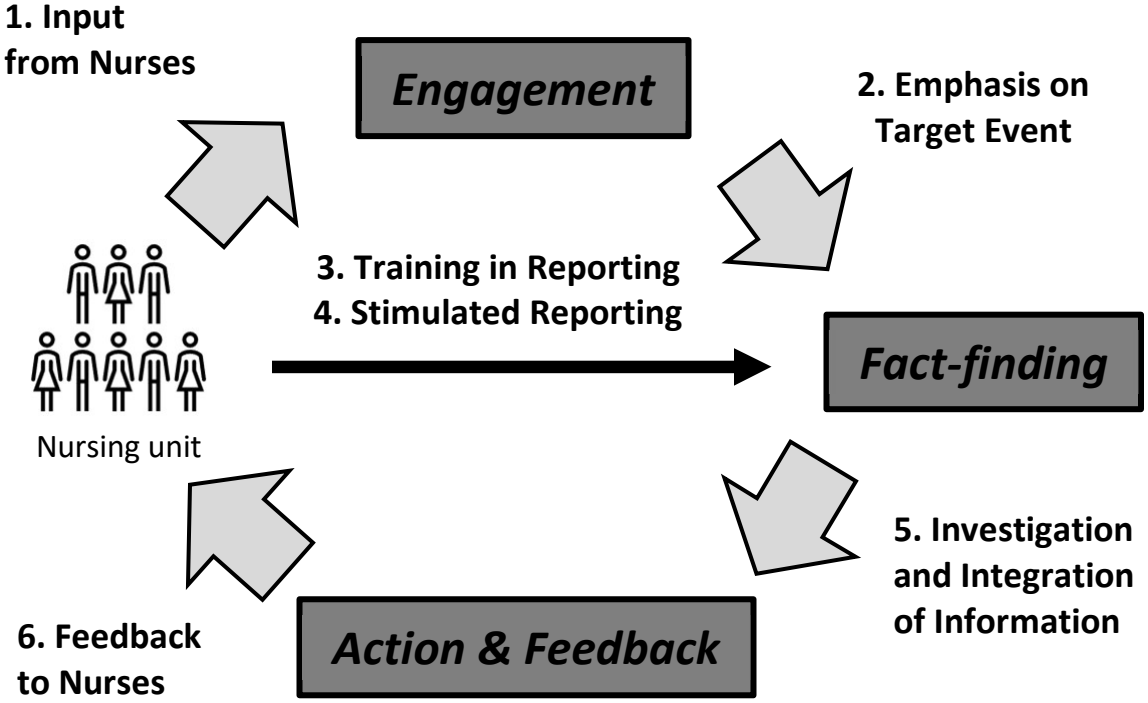
Safety Action Feedback and Engagement (SAFE) Loop: Three Phases and Six Steps Taken to Investigate Medication Safety Issues on Hospital Nursing Units

#### Phase One: Engagement

##### Step 1: Input from nurses about safety problems

A study implementation team, including a designated clinical champion, met with leaders of each nursing unit. First, recently reported medication safety issues were discussed. Unit leaders then introduced the project to frontline nurses, and invited suggestions about medication safety issues that the nurses saw as high priorities. The implementation team visited routine nursing “huddles” (brief meetings held at shift change) to encourage suggestions. Through this process, unit leaders developed an initial list of at least two or three medication safety issues.

##### Step 2: Selection of Target Event

In collaboration with the implementation team, unit leaders narrowed down the list of issues and prioritized one. This “Target Event” focused on a narrow well-defined issue that involved specific drug class(es), populations, type(s) of error(s), clinical situation(s), and/or contributing work-system factor(s). Each nursing unit was encouraged to choose a unique issue. Events related to regulatory documentation requirements were excluded. The implementation team communicated any issues that were not prioritized to hospital medication safety leaders, to be addressed separately from the study.

#### Phase Two: Fact-Finding

##### Step 3: Training in reporting

Concurrently with Step 2, nurses completed a brief mandatory online training module that emphasized participating in selection of the Target Event, reporting instances when it occurred, increasing reporting of near misses, describing any contributing work-system factors in the report narrative, and using the Situation, Background, Assessment, Recommendation (SBAR) format to organize the narrative.^23, 24^ Through sample cases and interactive questions, the training explained how work-system factors can contribute to safety events, and introduced five categories of factors (people, tools/technology, task, environment, and organization) that can create preconditions for errors and violations, drawn from the Systems Engineering Initiative for Patient Safety (SEIPS) model. ^25, 26^ Details have been published previously.^18^

##### Step 4: Stimulated reporting

After Target Event selection, the champion and implementation team revisited the daily huddles to announce the Target Event and encourage nurses to report instances when it occurred. Flyers posted in break rooms and sent by email reinforced this message. Throughout the implementation period, the team monitored the incidents being reported, periodically visited huddles, expressed appreciation when Target Events were submitted, and checked in with the nursing unit leaders about any reported Target Event.

##### Step 5: Investigation and integration of information

The team worked closely with nursing unit leaders and hospital safety leaders to conduct iterative abbreviated root-cause analyses (RCAs) for each Target Event. Compared with traditional RCAs,^27, 28^ these RCAs were designed to reveal major ongoing work-system factors rather than all potential causes.

On each nursing unit, the implementation team began by reviewing any incident reports submitted in the preceding six months and interviewing 8-15 frontline nurses. Each interview lasted 10-15 minutes and included one to three nurses at a time. Interviewers included physician investigators with human factors training and a qualitative methods expert. At the start of each interview, the team described the SAFE Loop, the unit’s Target Event, and confidentiality procedures. Interviewers asked open-ended questions with follow-up probes to elicit nurses’ experiences with and observations of Target Events and contributing factors, guided by the SEIPS model.^25, 29, 30^ Interviews were documented via hand-written notes; the identities of nurses were not recorded. We continued to conduct additional interviews until reaching thematic saturation, such that the last 1-2 interviews identified few, if any, new contributing work-system factors.^31^

Concurrently, the Pharmacist Manager for Medication Safety and the Chief Patient Safety Officer each provided insight into the history of the Target Event at the institution, including any policies, protocols, and prior attempts to mitigate the issue. As information came to light, the team interviewed additional stakeholders in relevant departments and programs, starting with open-ended questions and later seeking feedback on what had been learned so far. To explore how similar issues arose and were handled at other hospitals, we conducted targeted literature reviews and obtained input from experts at the Institute for Safe Medication Practices and the Hospital Quality Institute in California, two AHRQ-designated Patient Safety Organizations that routinely aggregate incident reports from large numbers of hospitals. During the investigation, the SAFE Loop team communicated regularly with local nursing unit leaders. Investigations culminated with a two to three page synopsis that included excerpts from incident reports and interviews, policies/protocols, and external sources as well as a cause-and-effect (Ishikawa) diagram that organized contributing work-system factors into five branches according to the SEIPS model.^25, 32^

#### Phase Three: Action and Feedback

##### Step 6: Feedback to nurses

The implementation team met with the leaders on each nursing unit and, as needed, leaders of relevant programs and departments to discuss findings and consider potential system-level mitigation strategies, such as changes to equipment/supplies, policies/protocols, documentation practices, or externally obtained resources. The goal was to prioritize one to three key contributing factors and propose one to three system-level change strategies. Nursing unit leaders and hospital nursing leaders were ultimately responsible for selecting locally appropriate mitigation strategies because they would be responsible for implementing the strategies. Once the nursing unit leaders chose the mitigation strategies, the SAFE Loop implementation team then added these to the synopsis, which nursing unit leaders distributed to frontline nursing unit staff. From initiation to distribution of the synopsis, the SAFE Loop lasted about 6-12 months on each unit, depending on the complexity of the contributing factors and potential mitigation strategies.

### Measures, Data Collection, and Analysis

#### Nursing Unit Characteristics

Descriptive variables came from the hospital’s operational datasets. Percentages, medians, interquartile ranges (IQRs) were calculated.

#### Phase One: Engagement

We counted and described medication safety issues suggested by nurses as well as the Target Events prioritized by unit leaders, extracted from study documentation. Dual reviewers trained in human factors and patient safety examined the issues suggested by nurses to identify commonalities across nursing units.

For each Target Event, we obtained hospital incident reporting datasets and extracted reports from the six-month period prior to implementation on each unit. Reviewers examined medication-related reports to identify relevant incidents.

#### Phase Two: Fact-Finding

We counted, classified, and described the contributing work-system factors for each Target Event. From synopses generated by the abbreviated RCAs, trained dual reviewers extracted unique work-system factors and classified each factor according to the five SEIPS model categories. Reviewers examined the contributing factors to identify commonalities across nursing units.

#### Phase Three: Action and Feedback

We counted and described system-level mitigation strategies for each Target Event, including the associated contributing factors. From the RCA synopses, dual trained research associates extracted the mitigation strategies and associated contributing factors, and then assigned categories from the SEIPS model (above);^25, 29, 30^ assigned categories from the Institute for Healthcare Improvement (IHI) Action Hierarchy (stronger, intermediate, weaker, where stronger mitigation strategies rely very little on humans);^33, 34^ scored domains of the Human Factors Intervention Matrix (feasibility, acceptability, cost/benefit, effectiveness, and sustainability [FACES]; scale 1-5 with 5 being the highest),^34, 35^ and identified the entities bearing responsibility for taking action (external entities, hospital-level entities, pharmacy, physicians, nursing unit leaders, and frontline nurses). Reviewers adjudicated responses and conferred with the broader study team to resolve any areas of uncertainty.

## RESULTS

### Nursing Unit Characteristics

Of the 10 SAFE Loop nursing units, 6 (60%) were medical and surgical floor units, 2 (20%) were intensive care units, and 2 (20%) were mixed acuity units. Nine (90%) treated adult patients, and 1 (10%) treated pediatric patients. Types of care included general medical care, cardiac care, medical oncology, transplant surgery, orthopedic trauma surgery, general surgical and trauma care, postpartum, and pediatric care. The median number of nurses per unit was 115.5 (IQR 96-118.5), and the median bed-days of patient care per unit per year was 20,200 (IQR 9,028 to 21,980).

### Engagement Phase

Nurses suggested 32 medication safety issues total (range 2-6 per unit, **Supplement**). Multiple issues related to pain medication (8 issues, 25%), delays in medication administration (8 issues, 25%), coordination and handoffs with other units and services (6 issues, 19%), use of high-risk medications (6 issues, 19%), challenges with automated dispensing cabinets (5 issues, 16%), coordination with medications taken at home (3 issues, 9%), and patient identification issues (2 issues, 6%).

See **Box 1** for a list of the 10 Target Events with definitions.

During the six months before SAFE Loop implementation on each unit, 14 incident reports total were submitted about these 10 Target Events (range 0-8 reports per unit, median 0.5, IQR 0-1.75).

### Fact-Finding Phase

Across the 10 Target Events, the abbreviated RCAs identified 175 contributing work-system factors total (range 11-29 factors per Target Event). These spanned the SEIPS model categories (**Table 1**). Common themes included workflow issues and time constraints (75 factors, 43%), accuracy and completeness of information (73 factors, 42%), cognitive load or distraction (45 factors, 26%), coordination or handoffs of care (49 factors, 28%), practice variations (49 factors, 28%), medication access including supply and location (42 factors, 24%), and usability of devices or environment (39 factors, 22%).

**Table 1:** Fact-finding Phase: Work-system Factors Identified as Potentially Contributing to Medication Safety Target Events on 10 Nursing Units.

|  | **Target Event Name**\* |  |  |  |  |  |  |  |  |  |  |
| **Type of Work-system Factor** † | Limited Local Supply | Coordination with Dialysis | Misplaced Home Meds | Pain Med Dispensing | Time Sensitive Meds | Pseudonyms | OR to ICU Handoffs | Barcodes on Fluids | Pain Med Orders | Antibiotic Delays | **Total by Type** |
|---|---|---|---|---|---|---|---|---|---|---|---|
| Organization, N | 8 | 6 | 6 | 2 | 5 | 4 | 2 | 2 | 4 | 4 | 43 (25%) |
| Physical Environment, N | 3 | 0 | 3 | 0 | 2 | 1 | 1 | 2 | 3 | 2 | 17 (9.7%) |
| Tools/Technology, N | 5 | 2 | 2 | 3 | 4 | 7 | 5 | 5 | 8 | 3 | 44 (25%) |
| Tasks, N | 5 | 1 | 5 | 4 | 2 | 2 | 5 | 2 | 6 | 6 | 38 (22%) |
| People, N | 8 | 3 | 2 | 5 | 4 | 1 | 5 | 0 | 3 | 2 | 33 (19%) |
| Total Factors by Event, N | 29 | 12 | 18 | 14 | 17 | 15 | 18 | 11 | 24 | 17 | 175 |

\* Defined in Box 1
† From the Systems Engineering Initiative for Patient Safety [SEIPS] Model<sup>25, 30</sup>

### Action and Feedback Phase

Across the 10 Target Events, nursing unit leaders selected 24 mitigation strategies total (range 1-4 strategies per Target Event, **Table 2**).

**Table 2:** Action and Feedback Phase: Qualitative Descriptions of Contributing Factors and Resulting Mitigation Strategies Selected by Leaders on 10 Nursing Units.

| **Target Event** | **Contributing Factors** | **Mitigation Strategies** |
|---|---|---|
| Limited Local Supply | “Stock-out reports” were available to Pharmacy but less familiar to nursing unit leaders. | Unit leaders will collaborate with Pharmacy to recommend adjustments to thresholds for Periodic Automatic Replenishment (PAR) for specific medications. |
|  | Some nurses waited until medications were completely gone before requesting refills. | Unit nurses will report recurring issues with inadequate supply for specific medications to unit leaders so that PAR levels can be adjusted. |
|  | Replenishment, reloading, and refilling of the automated dispensing cabinet sometimes occurred during periods when nurses routinely administer many medications, such as 7-10 am (“med pass”). | Pharmacy will limit PAR activities during high-activity periods. (Loading/refilling with a small amount will continue so that critical medications are available.) |
| Coordination with Dialysis | For most medications, formal protocols did not exist to guide coordination between floor units and hemodialysis. | Unit leaders and Pharmacy will adapt an existing vancomycin handoff protocol for additional medications that are often timed with hemodialysis. |
|  | Timing of medication administration tended to be a concern when patients were taken for dialysis with little advance warning, and the hemodialysis unit had a limited set of medications readily available for administration. | Hospital Nursing Shared Leadership Council will encourage nurses to be proactive in coordinating with hemodialysis nurses. |
| Misplaced Home Meds | When patients stored home medications with Security, nurses had difficulty knowing this and had no way to confirm whether medications were stored before patients were discharged. | The hospital Enterprise Information Systems Department created an alert in the electronic health record system to notify nurses during the discharge process that a patient has home medications stored with Security. |
|  | The hospital “Meds-to-Beds” program delivered newly prescribed medications from pharmacy to the bedside at the time of discharge. This created opportunities for new medications to be left behind. | Separately, the hospital Meds-to-Beds program was discontinued around this time, except for selected patients. |
| Pain Med Dispensing | Physician practices around ordering pain medications for as-needed (PRN) administration were variable. | Unit leaders and SAFE Loop team referred the issue to a hospital-wide multidisciplinary committee that was reviewing order sets used by physicians. |
|  | Automated dispensing cabinets had small displays that did not readily show desired details about the medication orders. | SAFE Loop team referred concerns about the displays to the manufacturer, which responded that changes to address the issue were planned already. |
| Time Sensitive Meds | Nurses occasionally had difficulty determining which physician was responsible for writing post-operative orders and reaching the correct physician in a timely way. | Hospital Nursing Shared Leadership Council will encourage nurses to be proactive in identifying the primary physician responsible for writing post-operative orders. |
|  | Departments differed in how their physicians prefer to be contacted. | Unit leaders will discuss the difficulties with leaders of physician departments, as needed. |
| Pseudonyms | Hospital Registration had a system that created pseudonyms by fusing two words. An issue with implementation led to multiple patients having the same first word. | Hospital Registration corrected the issue in the trauma naming process. |
|  | Automated dispensing cabinet displays did not readily show the complete pseudonym including both words, and did not update automatically after the patient’s real name was added in the electronic health record system. | SAFE Loop team referred concerns about pseudonym name visibility and real name updates to the manufacturer, which reported that changes were planned already. |
|  | Time pressures at the automated dispensing cabinet increased the risk that nurses might select the incorrect name. | Unit leaders will encourage frontline nurses to slow down when using automated dispensing cabinets, until planned changes to displays are implemented. |
| OR to ICU Handoffs | In rare circumstances during operations, anesthesiologists custom mixed medication infusions with nonstandard concentrations. | Anesthesia Department modified an existing OR-to-ICU handoff worksheet by adding an item on the use of any nonstandard concentrations. |
|  | Practices varied in terms of which types/sources of patient weights were used in weight-based dosing of infusions. | Anesthesia, nursing unit leaders, and Pharmacy will clarify the type/source of the patient’s weight that should generally be used for dosing. |
|  | Ideal body weight and dosing weight were not displayed in readily visible locations in the electronic health record system. | Unit leaders will discuss with the hospital Enterprise Information Systems Department the feasibility of adding ideal body and dosing weight to the banner on the lefthand side of the electronic health record. |
| Barcodes on Fluids | For heparin bags, the hospital pharmacy used large labels that could interfere with barcode scanning. | Pharmacy reduced the size of labels placed on heparin bags. |
|  | For one brand of dialysate, bags were large and had an unwieldy shape with a light-colored barcode that made scanning more challenging. | Unit leaders will submit Adverse Event Reports to the FDA regarding this brand of dialysate bags. Prior efforts to communicate with the manufacturer had not led to changes in the bag. |
| Pain Med Orders | Physician practices around ordering pain medications for as-needed (PRN) administration were variable, and nurses sometimes found orders to be unclear, ambiguous, or overlapping. | Unit leaders and SAFE Loop team referred the issue to the hospital-wide multidisciplinary committee on pain order sets as well as an Early Recovery After Cesarean Collaborative project. |
| Antibiotic Delays | The Emergency Department (ED) team sometimes transported patients to pediatrics units before antibiotic administration, when the antibiotics may be at the pharmacy or en route to the ED. | Unit leaders will encourage pediatric nurses to ask ED nurses during signout about the status of antibiotic administration and location of antibiotic doses. |
|  | Sometimes antibiotics arrived at the tube station in the ED when ED staff were engaged in other tasks and, thus, unaware. | Pharmacy will explore whether pharmacy technicians can call the ED nurses to confirm whether the ED nurses are ready to receive antibiotics at a specific tube station, for high-risk populations of patients. |
|  | ED nurses sometimes had difficulty obtaining IV access in pediatric patients and pediatrics nurses had greater experience. | Nursing Unit will explore whether a pediatrics resource nurse could go to ED to assist with IV placement for a certain high-risk population of patients. |
|  | In the ED, physician practices varied in terms of when weights were obtained and which types/sources of patient weights were used in weight-based dosing of antibiotics. | ED physician leadership will reinforce obtaining the actual weight early during the evaluation of infants and children who may have infections. |
|  |  | **Total: 24 strategies** |

Abbreviations: ED = emergency department; FDA = U.S. Food and Drug Administration; ICU = intensive care unit; IV = intravenous; PAR = periodic automatic replenishment; OR = operating room; PRN = *pro re nata* (as needed)

Reviewers found that, under the SEIPS model, these mitigation strategies emphasized organization (17 strategies, 65%) and tools/technology (7 strategies, 26%). The reviewers judged that many of the strategies (16, 67%) relied on human performance, making them weaker under the Institute for Healthcare Improvement Action Hierarchy. Applying the Human Factors Intervention Matrix, reviewers thought the strategies exhibited very high acceptability and favorable feasibility, cost/benefit, and sustainability; however, anticipated effectiveness was more moderate. Responsibility for taking action emphasized nursing unit leaders, hospital-level leaders, and pharmacy, with somewhat lower responsibility being assigned to physicians, frontline nurses, and external entities (e.g., product manufacturers). See **Table 3**.

**Table 3:** Action and Feedback Phase: Classification of Mitigation Strategies Selected by Leaders on 10 Nursing Units.

| **Categories** |  | **Strategies<br>(N=24)** |
|---|---|---|
| Type of Change, Systems Engineering Initiative for Patient Safety (SEIPS) model* |  |  |
|  | Organization, N (%) | 17 (71%) |
|  | Tools/technology, N (%) | 7 (29%) |
|  | Related to people, N (%) | 1 (4%) |
|  | Physical environment, N (%) | 1 (4%) |
|  | Task, N (%) | 0 (0%) |
| Institute for Healthcare Improvement Action Hierarchy |  |  |
|  | Stronger (relied less on human performance), N (%) | 2 (8%) |
|  | Intermediate, N (%) | 6 (25%) |
|  | Weaker (relied more on human performance), N (%) | 16 (67%) |
| Human Factors Intervention Matrix (scale 1-5, 5 = highest) |  |  |
|  | Feasibility, Median (IQR) | 4 (4-4) |
|  | Acceptability, Median (IQR) | 5 (4-5) |
|  | Cost/benefit, Median (IQR) | 4 (4-4.25) |
|  | Effectiveness, Median (IQR) | 3.5 (3-4) |
|  | Sustainability, Median (IQR) | 4 (3-5) |
| Responsible entities* |  |  |
|  | Hospital-level entities, N (%) | 8 (33%) |
|  | Pharmacy, N (%) | 8 (33%) |
|  | Nursing unit leaders, N (%) | 9 (38%) |
|  | Physicians, N (%) | 6 (25%) |
|  | Frontline nurses, N (%) | 5 (21%) |
|  | External entities (e.g., manufacturers), N (%) | 3 (13%) |

\*Each strategy could be counted multiple times

## DISCUSSION

The Safety Action Feedback and Engagement (SAFE) Loop is a novel intervention designed to proactively detect, investigate, and mitigate patient safety issues in hospital settings. Deployed on 10 nursing units randomized to the intervention, the SAFE Loop revealed high-priority medication issues that the hospital incident reporting system had seldom detected. Through abbreviated root cause analyses that relied on brief interviews with frontline nurses and other stakeholders, the intervention produced useful insights into contributing work-system factors, which often exhibited commonalities across nursing units. The process culminated in system-level mitigation strategies that appeared acceptable to stakeholders, feasible, low-cost, and sustainable, and for which responsibility was distributed among nursing units, pharmacy, other departments, and entities external to the hospital. However, several strategies still relied on human performance for success, which could attenuate potential effectiveness.

The SAFE Loop expands on existing techniques for proactively detecting latent safety risks in hospital settings, each of which has limitations. Failure modes and effects analysis is used to predict theoretical risks, but it has limited ability to discern which risks are most likely to cause harm.^36^ Executive walk rounds serve to elicit input from hospital staff, but the staff may be reticent about raising sensitive or complex issues.^37^ Incident reporting systems function proactively when they learn from near misses, leveraging the fact that each harmful safety event is often preceded by numerous near misses.^38^ However, hospital reporting systems under-detect many problems, capture few contributing work-system factors, and by themselves produce weak mitigation strategies.^39–47^

Proactive approaches to enhancing patient safety should, ideally, involve meaningful engagement with frontline clinicians and provide feedback to clinicians about steps taken to mitigate safety risks because these are fundamental to a hospital’s culture of safety, patient outcomes, and the work environment for clinicians.^48–53^ Here, the SAFE Loop’s clinician-facing and closed-loop approach are noteworthy strengths. The SAFE Loop brought resources directly to the units to assist in detecting and resolving issues of concern, and prompted the involvement of stakeholders including frontline nurses, nursing leaders, hospital-level departments and teams, pharmacy leaders, physicians, and external entities such as vendors of medication-related technologies. Across the 10 nursing units that implemented the SAFE Loop, commonalities in medication safety issues meant that the hospital was able to generalize findings from one nursing unit to others. For example, in response to SAFE Loop findings, the hospital instituted system-wide changes to mitigate three Target Events (medications left behind at discharge, difficulty using bar scanners on certain large bags of fluid, and overly similar pseudonyms for trauma patients).

To address certain safety issues and contributing factors uncovered by the SAFE Loop, more in-depth evaluation and specific expertise may be required. For example, hospitals could leverage operations research engineering to optimize nursing workflows and medication supply systems,^54^ and human factors engineering to redesign cognitively demanding, high-risk tasks.^13^ To better integrate and improve the interpretability of clinical information across different electronic platforms, device manufacturers may need to leverage human-centered design principles and conduct more testing in busy clinical environments.^55, 56^

Strengths of the SAFE Loop include a strong theoretical framework and a robust multistage, iterative development, testing, and refinement process,^17^ but the intervention has several potential limitations. Key steps and outputs rested on professional judgments by nursing leaders, rather than theoretical or data-driven considerations. For example, nurse-prioritized safety issues might diverge from the most severe events or the priorities of patients and other stakeholders.^57^ By centering stakeholder engagement in this way, the SAFE Loop permitted local “tailoring,” a characteristic that facilitates the uptake of new interventions, but this contributes to variation.^58^ The resources involved in implementing complex, multifaceted interventions like the SAFE Loop can pose barriers to adoption and sustainability. Finally, the present analysis was limited to one hospital, post-hoc, and based on judgments by trained reviewers. Ongoing work is examining the effects of the SAFE Loop on rates of medication errors and adverse drug events.

## Conclusions

The SAFE Loop proactively identified medication safety issues that were rarely detected via traditional incident reporting, revealed in-depth actionable insights into contributing factors, and produced feasible system-level mitigation strategies. Hospitals could add the SAFE Loop as a novel proactive strategy for improving safety through the engagement of frontline nurses.

### Box 1 Engagement Phase: Medication Safety Target Events Prioritized on 10 Nursing Units

1. <u>Limited Local Supply:</u> Potential delays in medication administration due to limited supply in the automated dispensing cabinets on the unit;
2. <u>Coordination with Dialysis:</u> Medication administration issues related to coordination of care with hemodialysis;
3. <u>Misplaced Home Meds:</u> Issues where patients’ home medications were not found or may have been left behind at discharge;
4. <u>Pain Med Dispensing:</u> Challenges pulling the correct pain medication from the automated dispensing cabinet under the correct prescribing order;
5. <u>Time Sensitive Meds:</u> Issues with the administration of time-sensitive medications around due times;
6. <u>Pseudonyms:</u> Risks of wrong-patient medication errors or unsafe conditions due to patient name pseudonyms;
7. <u>Operating Room (OR) to Intensive Care Unit (ICU) Handoffs:</u> Potentially unsafe medication conditions occurring during transitions of care from the OR to the ICU;
8. <u>Barcodes on Fluids:</u> Challenges scanning barcodes on large bags of fluid;
9. <u>Pain Med Orders:</u> Orders for pain meds that may be unclear on timing or selection among multiple drug and dosing options; and
10. <u>Antibiotic Delays:</u> Risks of delays in the administration of antibiotics to infants and children who may have serious bacterial infections.

## Acknowledgements

We are grateful for the partnership and assistance of David Marshall, Rita Shane, Anita Gerard (senior administrators in nursing and pharmacy); Laura Daniels, Oscar Abarca, Pamela De La Cruz, Rowena Pratap, Kristoffer Alberto, Jimmy Nguyen, Lyubov Tashlyk, Carol Mention, Saisunee Vongkavivathanakul, Melanie Barone, Kimako Desvignes, Herson Portillo, Teresa Tandoc, Ann Gilligan, Alice Chan, Maureen Chin (nursing unit leaders); Rollin J. (Terry) Fairbanks, Patricia McGaffigan, Nancy Dunton, Robert Imhoff, and Matthew Grissinger (external advisors): Connie Ulrich (data and safety monitor); Karen Kaiser, Sara McCleskey, Joshua Pevnick, Xi Zhu (technical advice); nurses on study nursing units (4NW, 3NW, 5N, 5SCCT, 6N, 6S, 3SE/SW, 4SE/SW, 7E/7NW, 2SCCT, 4N-SCCT/6-SCCT, 4S-SCCT, 4NE); Annette Bell, Grace Rangel, Maxim Ptacek (support staff).

## Trial Registration

ClinicalTrials.gov Number NCT05381441

## Ethical Disclosure

The Cedars-Sinai Institutional Review Board (IRB) approved this research (STUDY00001025). The IRB considered the intervention to be quality improvement work, and the data collection activities to be human subjects’ research. Informed consent was not required for activities described in this paper.

## Data Availability Statement

Study data include peer-review protected information; therefore, data sharing is not feasible.

## Public Involvement Statement

This research project received ongoing input and feedback from external experts in medication safety, incident reporting, patient safety in hospitals, nursing quality of care, nursing research ethics. This included representatives of the Institute for Safe Medication Practices (ISMP) and the Hospital Quality Institute (HQI), two Patient Safety Organizations designated by the Agency for Healthcare Research and Quality (AHRQ).

## Conference Presentation

This work was presented at the May 2026 Society of General Internal Medicine (SGIM) Annual Meeting, National Harbor, Maryland.

