## Appendix for "Ability of the SAFE Loop to Proactively Investigate Medication Safety Issues on Hospital Nursing Units: Intervention Arm of a Cluster Randomized Clinical Trial"

### Supplement

**Table: Engagement Phase: Qualitative Descriptions of Medication Safety Issues Suggested by Front-line Nurses and Target Events Prioritized by Leaders of 10 Nursing Units**

| Nursing Unit Type | Issues Suggested by Front-Line Nurses | Leaders Prioritized Issue as the Unit’s Target Event | Incident Reports from Unit in Preceding 6 Months, N * |
| --- | --- | --- | --- |
| Medical Floor Unit | Limited Local Supply: Potential delays in medication administration due to limited supply in the automated dispensing cabinets on the unit | Yes | N = 1 |
| | Questions about the training and experience that nurses need to administer high-risk medications | -- | -- |
| | Potential difficulties with counting large numbers of pills when a patient’s own medications are stored in the automated dispensing cabinet | -- | -- |
| Medical Floor Unit | Coordination with Dialysis: Medication administration issues related to coordination of care with hemodialysis | Yes | N = 1 |
| | Potential for delayed or missed doses of medication that can occur during intra-hospital transfers of patients to different care areas or levels of care | -- | -- |
| Medical Floor Unit | Misplaced Home Meds: Issues where patients’ home medications were not found or may have been left behind at discharge | Yes | N = 0 |
| | Risks of administering a medication to a different patient who had an order for the same drug and dose | -- | -- |
| | Risks involving inotropes or other high-alert medications | -- | -- |
| | Potential for miscommunication between infusion pumps and the medication administration record in the electronic health record system | -- | -- |
| | Issues related to nurses obtaining controlled substances from automated dispensing cabinets | -- | -- |
| | Risks of potential overdoses of opioid analgesics | -- | -- |
| Medical Floor Unit | Pain Med Dispensing: Challenges pulling the correct pain medication from the automated dispensing cabinet under the correct prescribing order | Yes | N = 8 |
| | Potential for confusion among orders for as-needed (PRN) and “breakthrough” pain medication | -- | -- |
| Combined Intensive Care and Floor Unit | Time Sensitive Meds: Issues with the administration of time-sensitive medications around due times | Yes | N = 2 |
| | Complex processes needed to acquire and infuse intravenous (IV) drips, Patient Controlled Analgesia (PCA), and epidurals when the medications are stored in automated dispensing cabinets | -- | -- |
| | Risks of antibiotics not being infused | -- | -- |
| | Potential for confusion about how to waste fentanyl patches correctly | -- | -- |
| | Challenges in determining the correct concentration of dobutamine | -- | -- |
| Surgical Floor Unit | Pseudonyms: Risks of wrong-patient medication errors or unsafe conditions due to patient name pseudonyms | Yes | N = 0 |
| | Concerns about potential underuse of prophylaxis against venous thromboembolism due to missing orders | -- | -- |

| | | | |
| --- | --- | --- | --- |
| | Challenges that patients may experience with managing medications at home possibly related to a need for more counseling by nurses or pharmacists | -- | -- |
| Medical Intensive Care Unit | <u>OR to ICU Handoffs:</u> Potentially unsafe medication conditions occurring during transitions of care from the operating room to the intensive care unit | Yes | N = 0 |
| | Concerns about physicians asking to place verbal orders, counter to institutional policy | -- | -- |
| Surgical Intensive Care Unit | <u>Barcodes on Fluids:</u> Challenges scanning barcodes on large bags of fluid | Yes | N = 0 |
| | Concerns about handoffs related to maintaining the correct dosing of high-risk infusions when patients move to/from other clinical areas (especially operating room) | -- | -- |
| | Concerns about orders for 3% normal saline (e.g., inconsistency, titration parameters, stop parameters, and discrepancies among orders) | -- | -- |
| | Variable practices in continuous renal replacement therapy across physicians | -- | -- |
| Peripartum Unit | <u>Pain Med Orders:</u> Orders for pain meds that may be unclear on timing or selection among multiple drug and dosing options | Yes | N = 0 |
| | Medication orders that may appear contraindicated because of a patient’s past medical history | -- | -- |
| Combined Intensive Care and Floor Unit | <u>Antibiotic Delays:</u> Risks of delays in the administration of antibiotics to infants and children who may have serious bacterial infections | Yes | N = 2 |
| | Concerns about dosing medications correctly due to issues related to weight-based dosing | -- | -- |
| | Issues related to care transitions between the intensive care unit and floor unit | -- | -- |
| **Totals** | **32 issues** | **10 events** | **14 reports** |

* Incident reports that were filed on the same nursing unit during the six months prior to implementation of the SAFE Loop intervention and that addressed situations similar to the Target Event. “—” means no or not applicable.

Abbreviations: Med = medication; admin = administration; OR = operating room; PCA = patient controlled analgesia; ICU = intensive care unit; IV = intravenous; PRN = *pro re nata* (as needed)
